# Seasonal variation in gonorrhoea diagnoses: an ecological study of testing and diagnoses using national surveillance data in England, 2012-2025

**DOI:** 10.64898/2026.11.26.26368890

**Authors:** George Baldry, Roeann Osman, Jo Gibbs, Hamish Mohammed, Elizabeth Fearon

## Abstract

**Aims:** Seasonal patterns in STI diagnoses could inform health service planning and epidemic preparedness, but we lack up-to-date understanding. We assessed within-year variation in gonorrhoea diagnoses and the extent to which seasonality was related to testing patterns in England following a period of changes in sexual behaviour, service access and interventions.

**Methods:** We used weekly records of gonorrhoea tests and diagnoses at sexual health services between 2012 and 2025 using GUMCAD STI surveillance data. We described within-year variation using relative amplitude, calculated correlation between tests and diagnoses and tested for significance using harmonic regression. Analyses were stratified into gay, bisexual and other men who have sex with men (GBMSM), women and heterosexual men.

**Results:** These analyses used 23,147,516 tests for and 686,331diagnoses of gonorrhoea. The highest proportion of tests were in women (55.5%) while the highest proportion of diagnoses were in GBMSM (53.7%). All groups had similar relative amplitude of tests while heterosexual men had lower relative amplitude in diagnoses. Numbers of weekly tests and diagnoses were most strongly correlated in GBMSM (ρ=0.95). Seasonal harmonic terms improved model fit in all three groups. This was only independent of testing volume in GBMSM but with a modest effect size (Risk ratio:1.04, 95% confidence intervals: 1.03-1.05).

**Conclusions:** Seasonal variation in gonorrhoea diagnoses in England appears to be partly explained by seasonal variation in testing. A small independent seasonal effect remained among GBMSM. These findings highlight the importance of accounting for healthcare utilisation when interpreting trends in STI surveillance.

## Introduction

Since the early 2000s there have been substantial changes in sexually transmitted infection (STI) epidemiology and sexual health service (SHS) provision in England[1, 2]. There has been a general increasing trend in gonorrhoea and syphilis diagnoses over this period[1], as well as outbreaks of emerging pathogens such as mpox[3], and re-emerging pathogens such as *Shigella* spp[4, 5]. These increases have occurred alongside changes in sexual behaviour such as shifting numbers of lifetime sexual partners and an expansion in the range of sexual practices reported[6–9].

There has been large-scale restructuring of sexual healthcare in England over this period. Most STI testing in England involves free in person attendances at SHSs or, through free online postal self-sampling for STIs, with expansion beginning in 2015 and increasing in response to the COVID-19 pandemic. There has also been the introduction of interventions such as HIV pre-exposure prophylaxis (HIV-PrEP)[1, 10, 11]. These changes highlight the importance and complexity of untangling the impact of both longer and within-year trends, such as seasonality, on STI diagnoses. This may inform outbreak preparedness, support for strategic planning within SHSs, as well as monitoring and evaluation for novel interventions.

Seasonality in infectious diseases often arises due to environmental variation on factors such as host-host interactions and host immunology[12]. Seasonal patterns have been shown in bacterial STIs such as chlamydia, gonorrhoea and syphilis, with peaks in diagnoses often associated with the summer or after public holidays (such as Christmas or New Year’s Eve)[13, 14]. These regular patterns are hypothesised to occur due to seasonal changes in sexual behaviour and social opportunities, which may increase rates of sexual mixing[15]. Evidence for seasonal variation in sexual behaviour is also observed in annual birth patterns and abortions[16, 17].

Seasonality in STIs has been observed in the USA[17, 18], India[19], China[20, 21], Australia[15, 22] and South Korea[23]. STI seasonality has been identified in the UK in datasets ranging 1984-1989 and 1990-1996, with an observed peak of diagnoses in the first (January to March) and third (July to September) quarters of the year[13, 14]. More recent analyses have accounted for seasonal or calendar-related effects through the inclusion of adjustment factors [24, 25].

It is important to assess whether these previously identified patterns persist within the context of recent changes in STI epidemiology and service delivery. This study uses national surveillance data to characterise seasonal trends in gonorrhoea diagnoses in England between 2012 and 2025. The study aims to identify if gonorrhoea diagnoses display recurring annual seasonality and to what extent this variation is associated with testing activity and service disruption. Secondarily, we describe whether this varies between different testing settings and demographic groups.

## Methods

This analysis used weekly aggregated data from the Genitourinary Medicine Clinic Activity Dataset STI Surveillance System (hereafter ‘GUMCAD’), an electronic, pseudonymised, individual-level dataset, which includes routinely collected data on STI tests and diagnoses at publicly provided SHSs (both in person and online) in England[26]. GUMCAD also contains demographic data on service attendees. Most STI testing in England is open access, free at the point of delivery and involves in person attendances at SHSs or online postal self-sampling kits. A minority of tests are completed in private clinics and general practice, although these are not reported to GUMCAD. Data on all England residents attending SHSs in England between Jan 2012 and Dec 2025 that were age 15+ were included in the analysis.

### Outcomes

We examined the number of gonorrhoea diagnoses and tests per epidemiological week (from 1-52) per stratification. Percentage test positivity was also calculated (total diagnoses/total tests x 100) per week. Weeks were classed as ‘during the COVID-19 pandemic response’ if they included days that fell between 23^rd^ March 2020 and 19^th^ July 2021, the period over which time widescale restrictions to population movement and service availability were in place [27].

### Demographic variables

Demographic values were self-reported during the patient’s attendance at a SHS. All analyses were stratified into three groups based on reported gender and sexual orientation; these groups were: women, heterosexual men, and gay or bisexual men (GBMSM). Women were not further stratified based on sexual orientation due to the number of sparse weekly cells in women who exclusively have sex with women. Additional stratifications were used in descriptive analyses, including region of residence (North, Midlands, South, London), age group (15-24, 25-34, 35-44 and 45+) and ethnicity (Asian, Black, Mixed, White or Other; these are ethnic groups defined by the Office for National Statistics and have been aggregated into larger groups to avoid data sparsity). We also compared outcomes between in person and online SHSs. The number of online tests was based on the online postal self-sampling kits that were returned by service users (not the number of kits that were requested or posted).

### Stages of analysis

This analysis occurred in four stages: first, we characterised descriptive within-year variation for each demographic group; second, we assessed the relationship between testing and diagnoses, thirdly, we assessed evidence for recurring periodicity; finally, we used harmonic regression to estimate annual seasonal effects before and after adjustment for testing volume.

### Descriptive analysis

The mean diagnoses and tests for each week in the year (1-52) across the study period (2012-2025) were calculated and plotted. The peak and trough weeks, amplitude of change and relative amplitude (overall mean to peak/overall mean) were calculated for these weekly mean values. Relative amplitude was used predominantly as it allows comparison between groups with different levels of testing/diagnoses and between different outcome measures. Exploratory analyses stratified by sexual orientation, age group, region and test setting were undertaken but are not reported in detail because small weekly counts within strata produced substantial variability, limiting interpretation of apparent seasonal patterns.

### Statistical analysis

Spearman’s correlation coefficient was calculated to quantify the correlation between number of diagnoses and testing volume.

Autocorrelation between weeks was examined using ACF (autocorrelation function) analyses to test whether there were any recurring temporal patterns with the assumed 52-week (annual) cycle for both tests and diagnoses. Wavelet analysis was also used to assess the presence and stability of annual periodicity over the study period (wavelet analyses would also identify any alternative cycles [such as bi-annual][28]).

Harmonic regression models were used to identify seasonality in diagnoses; these models use paired sine and cosine terms as explanatory variables to identify the timing and amplitude of regular peaks and troughs. All models were adjusted for the running weekly index as a linear and quadratic term to control for the observed secular trends, as well as surveillance and testing changes over time. Negative binomial regression was selected *a priori* because it accommodates overdispersed count data. Overdispersion was confirmed by comparing the variance in diagnoses count with the mean. Methods used to calculate the amplitude and phase angle (peak week) of gonorrhoea diagnoses (including the calculation of 95% confidence intervals using a seasonal block bootstrap with 1000 replicates) were adapted from Berry *et al’*s analysis of influenza seasonality in Bangladesh[29, 30]. Peak week estimates were only reported for models with seasonality present.

Regressions were completed both with and without inclusion of an offset term for the number of weekly tests (log transformed number of tests) to assess whether any observed seasonality in diagnoses were independent of testing volume. The presence of seasonality was determined by calculating the difference in Akaike’s Information Criterion (AIC) and the likelihood ratio test between models with and without 52-week harmonic sine and cosine terms. As a sensitivity analysis, models were run using only pre– or post-COVID-19 weeks, with the exclusion of weeks with COVID-19-associated lockdowns, and also with additional adjustment for bank holiday closures.

### Ethics statement

Ethical approval for this study was granted by the UKHSA Research and Ethics Governance Group (REGG; ref: R&D 644).

## Results

### Overall surveillance trends

This analysis utilised 728 weeks between 2012 and 2025, this period included 23,147,516 tests for and 686,331 diagnoses of gonorrhoea recorded within GUMCAD. The majority of tests were among women (55.5% compared to 30.4% of tests by heterosexual men and 14.2% by GBMSM), while most diagnoses were among GBMSM (53.7% compared to 24.3% in women and 22.0% in heterosexual men). Overall positivity was highest among GBMSM (11.2%), compared to heterosexual men (2.1%) and women (1.3%) (table 1 and supplementary table S1).

**Table 1.** Characteristics of gonorrhoea testing and diagnoses in England, 2012– 2025, by population group.

|  | Gay, bisexual and other men who have sex with men | Heterosexual men | Women | Total |
|---|---|---|---|---|
| Tests, n (%) | 3278131 (14.2%) | 7032914 (30.4%) | 12836471 (55.5%) | 23147516 (100.0%) |
| Diagnoses, n (%) | 368567 (53.7%) | 150899 (22.0%) | 166865 (24.3%) | 686331 (100.0%) |
| Overall positivity, % | 11.2% | 2.1% | 1.3% | 3.0% |
| Mean weekly tests (Standard Deviation) | 4502.9 (2645.9-6359.9) | 9660.6 (8121.5-11199.7) | 17632.5 (14617.7-20647.4) | 31796.0 (26377.1-37215.0) |
| Mean weekly diagnoses (Standard Deviation) | 506.3 (311.3-701.2) | 207.3 (148.7-265.9) | 229.2 (143.7-314.8) | 942.8 (623-1262.5) |
| Online tests, % | 29% | 23% | 31% | 28% |
| face-to-face tests, % | 71% | 77% | 69% | 72% |

Over the study period there was a large increase in the number of weekly gonorrhoea diagnoses, with the peak in diagnoses occurring in 2023 for all three groups (see figure 1). GBMSM saw the largest increase in diagnoses over time from 275 mean weekly diagnoses in 2012 to 907 in 2023 (229.8% increase). This was followed by women (135 to 374, 177.1% increase) and heterosexual men (141 to 299, 112.1% increase). While women had the highest overall share of tests, the largest increase in testing was in GBMSM, increasing from 1863 mean weekly tests in 2012 to 9555 in 2025 (412.8% increase)

**Figure 1.**
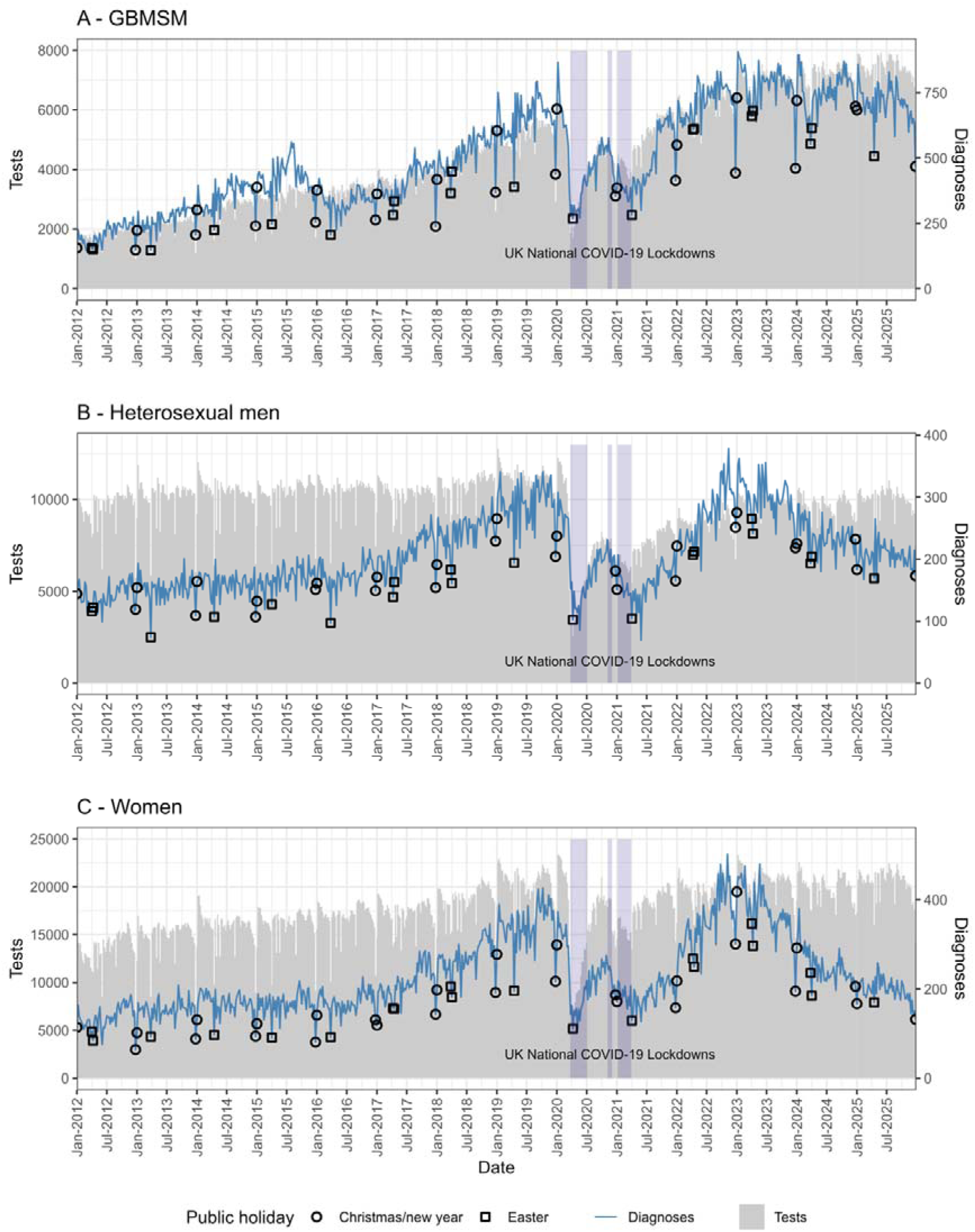
Weekly gonorrhoea tests and diagnoses in England, 2012–2025, by population group. Weekly numbers of gonorrhoea tests and diagnoses recorded in GUMCAD among gay, bisexual and other men who have sex with men (GBMSM), heterosexual men and women. Tests and diagnoses are plotted using different y-axis scales so the relative heights of the test and diagnosis series should not be directly compared. The diagnoses and test counts have been scaled so that the week with the maximum number of tests and diagnoses are the same height. Shaded periods indicate COVID-19-associated restrictions, and markers indicate weeks containing major bank holidays associated with sexual health service disruption.

During the first COVID-19 lockdown, the mean number of tests dropped in all groups (GBMSM: by 43.2%; Women: 50.0%; Heterosexual men 60.5%) compared to the same weeks in 2019. The impact of subsequent lockdowns was not as extreme (see figure 1). More detailed description of trends and differences in testing between demographic groups have been reported previously[1, 31].

### Within year variation

#### Overall

Using the mean weekly number of tests and diagnoses, we observed moderate within-year variation in all three groups, see table 2. GBMSM (diagnoses: 0.44; tests: 0.41) and women (diagnoses: 0.48; tests: 0.45) had a similar relative amplitude (mean to peak/mean) in diagnoses and tests. Heterosexual men had a lower relative amplitude of diagnoses (0.28) compared to tests (0.41). Within-year fluctuations were modest relative to the substantial secular changes in testing and diagnoses over the study period (see figures 1-2 and supplementary figure S1), particularly after exclusion of COVID-19-associated weeks.

**Figure 2.**
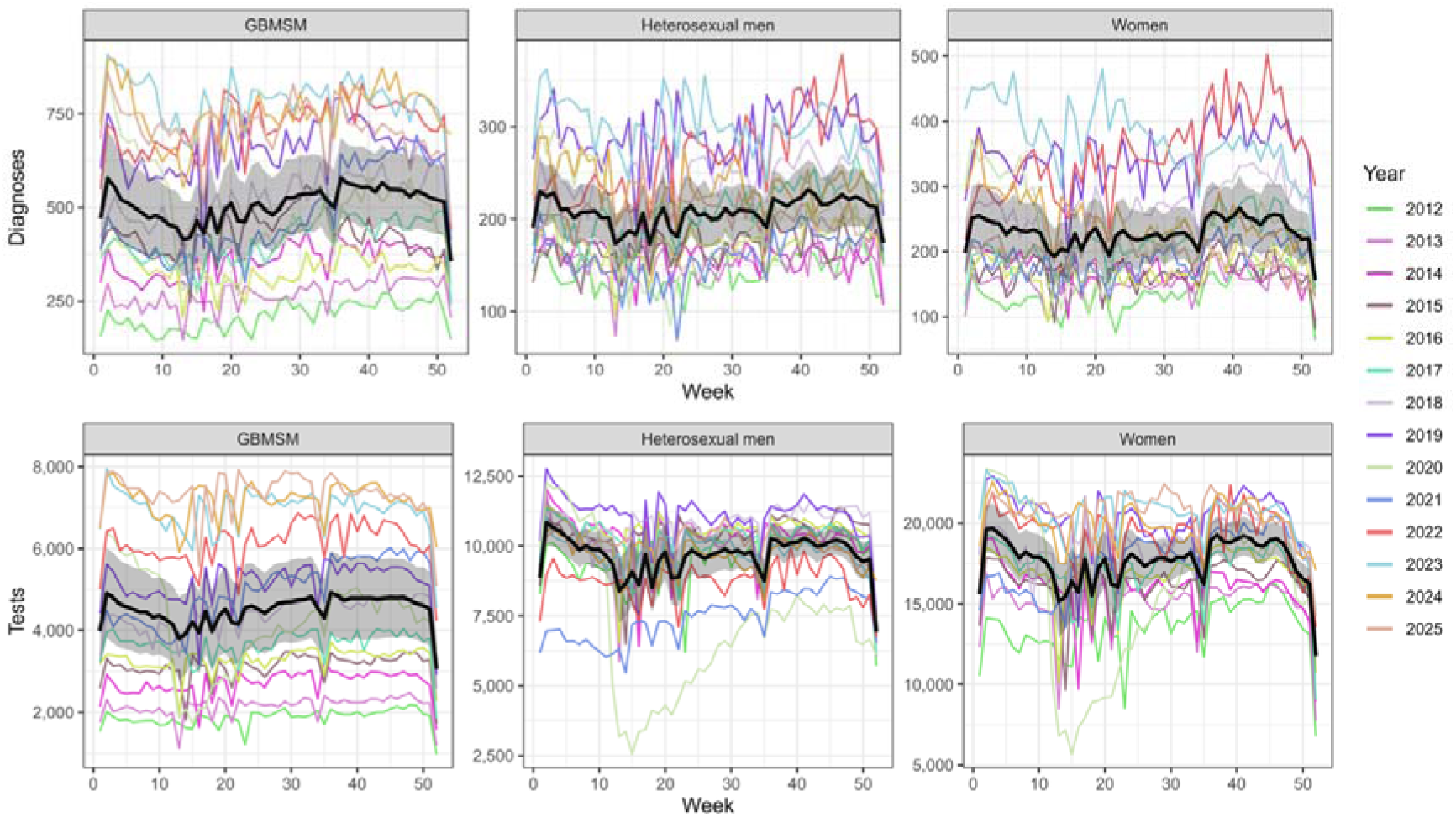
Within-year variation in gonorrhoea testing and diagnoses in England, 2012– 2025, by population group. Mean numbers of gonorrhoea tests and diagnoses for each epidemiological week (1–52), with 95% confidence intervals, calculated across 2012–2025, among GBMSM, heterosexual men and women.

**Table 2.** Descriptive within-year variation in gonorrhoea testing, diagnoses and test positivity in England, 2012–2025.

| Population | Measure | Seasonal peak week | Seasonal trough week | Relative amplitude |
|---|---|---|---|---|
| GBMSM | Diagnoses | 36 | 52 | 0.44 |
|  | Tests | 36 | 52 | 0.41 |
|  | Positivity | 42 | 8 | 0.11 |
| Heterosexual men | Diagnoses | 41 | 18 | 0.28 |
|  | Tests | 2 | 52 | 0.41 |
|  | Positivity | 52 | 18 | 0.23 |
| Women | Diagnoses | 41 | 52 | 0.48 |
|  | Tests | 3 | 52 | 0.45 |
|  | Positivity | 41 | 22 | 0.14 |

Stratified descriptive analyses showed broadly similar within-year patterns in testing and diagnoses across age groups, regions and ethnic groups, with greater variability in strata with smaller numbers, particularly for positivity (see figures S2-S4 and tables S3-S5).

### Public Holiday effects

Reduced test and diagnosis counts were consistently seen in weeks with associated bank holidays, with corresponding service reductions across the period (figure 1). A reduction in diagnoses during Christmas and a subsequent New Year recovery (first week of the year) was strongest in GBMSM (33.1% dip and 47.8% rebound relative to preceding week) and women (33.3% dip and 51.3% rebound), followed by heterosexual men (20.3% dip and 23.4% rebound). Week 52 was also the diagnosis trough in every age group and every region for GBMSM. It was also the trough across all four age groups in women and across the Midlands, North and South (see figure S2-3); testing also reached its minimum in week 52 across the same groups. Excluding the week of Christmas from relative amplitude calculations reduced seasonal amplitude in testing among GBMSM (0.44 to 0.31) and women (0.48 to 0.32) but not heterosexual men (0.28 to 0.28). This indicates that Christmas-associated service alterations contributed to descriptive within-year variation among GBMSM and women.

### Relationship between testing and diagnoses

Seasonal variation in test positivity was generally smaller than variation observed in diagnoses and testing volume, particularly for GBMSM (0.11) and women (0.14, heterosexual men: 0.23). When this was stratified by test setting (in person vs. online) we observed that the relative amplitude observed in in person positivity was higher before than after the COVID-19 pandemic for GBMSM (0.30 to 0.15). Annual fluctuations in test positivity in women and heterosexual men followed a less obvious seasonal pattern (see figure S5).

GBMSM had the strongest correlation between weekly diagnoses and tests, with a value of 0.95 over the whole period (Figure 3). This declined following the COVID-19 pandemic but was consistent regardless of test setting (In person: ρ=0.69; online: ρ=0.66). Overall, the correlation between tests and diagnoses was higher in women (ρ = 0.79, p<0.001) than heterosexual men (ρ = 0.28, p<0.001). Following the COVID-19 pandemic, the correlation between number of tests and diagnoses is higher in online than in person SHS for both women (in person: ρ = 0.03, p=0.663, online: ρ = 0.62, p<0.001) and heterosexual men (in person: ρ = 0.19, p=0.004, online: ρ = 0.62, p<0.001).

**Figure 3.**
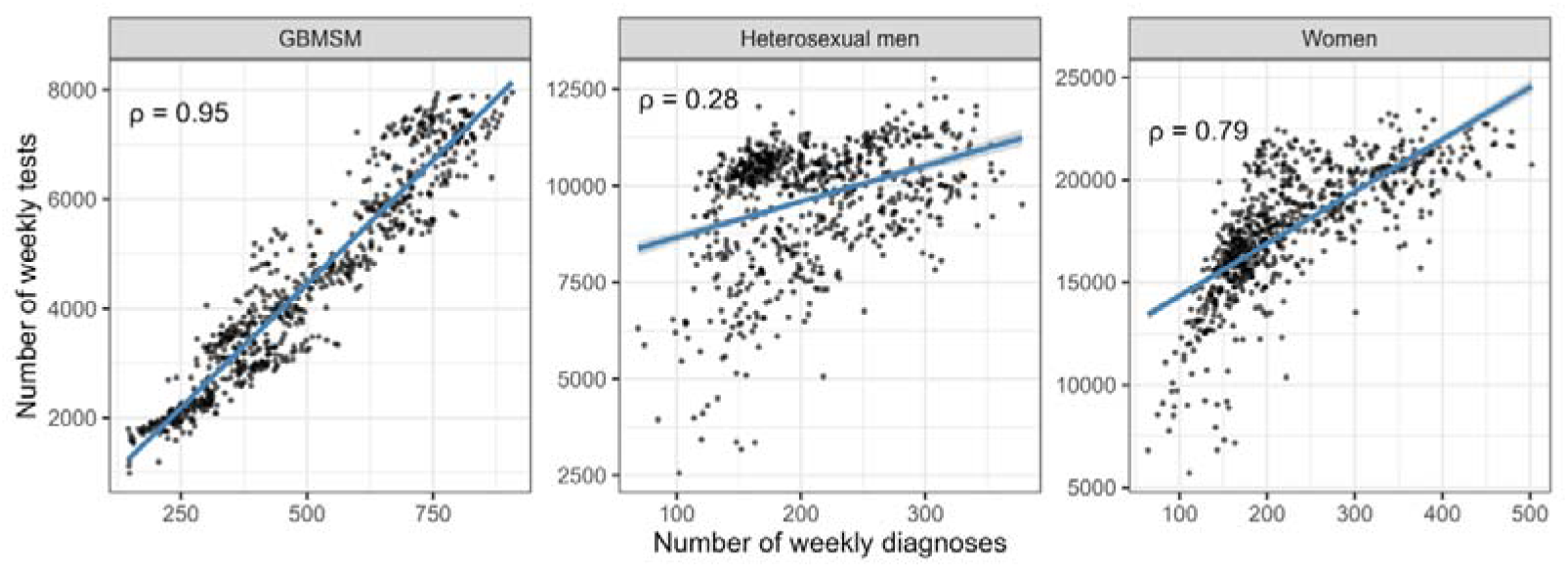
Relationship between weekly gonorrhoea testing and diagnoses in England, 2012–2025, by population group. Relationship between weekly numbers of gonorrhoea tests and diagnoses among gay, bisexual and other men who have sex with men (GBMSM), heterosexual men and women. Spearman’s correlation coefficients (*ρ*) quantify the correlation between weekly testing volume and diagnoses.

Post-COVID correlations remain consistently positive across regions among GBMSM (ρ=0.53–0.78) but were much more heterogenous in women and heterosexual men. Complete correlation results shown in table S7.

### Evidence for recurring annual periodicity

There was limited evidence of an annual lag using autocorrelation analyses, which were dominated by short term temporal dependence and demonstrated only weak evidence for autocorrelation with weeks 52-weeks prior. Wavelet methods did not identify any stable annual periodicity or alternative periodic cycles (e.g. 6 months instead of 1 year). Results shown in supplementary figures S7-8.

### Regression modelling

Using negative binomial regression models, we observed that annual harmonic terms substantially improved model fit in heterosexual men, GBMSM and women (ΔAIC 115.5–165.2; all likelihood ratio test (LRT): p<0.001), shown in table 3. These estimated that seasonal amplitudes corresponded to 5–8% increases between yearly mean and seasonal peak. This was highest in GBMSM [Rate Ratio (RR) 1.08; 95% CI: 1.06-1.10), followed by heterosexual men (RR 1.06; 1.03-1.08) and women (RR 1.05; 1.03-1.08). Seasonal peak weeks for heterosexual men (43.7 [40.4 – 47.2]) and women (43.8 [39.1 – 48.6]) coincided in late October, with the GBMSM peak being in September (38.5 [36 – 40.9]).

**Table 3.** Harmonic regression estimates of annual seasonality in gonorrhoea diagnoses before and after adjustment for testing volume.

|  | **delta AIC\*** | **LRT p value\*** |  | **amplitude RR** | **95% CI** |  | **peak week** | **95% CI** |
|---|---|---|---|---|---|---|---|---|
| **Diagnoses only** |  |  |  |  |  |  |  |  |
| Heterosexual men | 115.52 | <0.001 |  | 1.06 | 1.03 - 1.08 |  | 43.7 | 40.4 - 47.2 |
| GBMSM | 132.49 | <0.001 |  | 1.08 | 1.06 - 1.10 |  | 38.5 | 36 - 40.9 |
| Women | 165.22 | <0.001 |  | 1.05 | 1.03 - 1.08 |  | 43.8 | 39.1 - 48.6 |
| **Test adjustment** |  |  |  |  |  |  |  |  |
| Heterosexual men | 0.50 | 0.106 |  | 1.02 | 1.01 - 1.04 |  |  |  |
| GBMSM | 32.99 | <0.001 |  | 1.04 | 1.03 - 1.05 |  | 39.8 | 37 - 42.7 |
| Women | -0.51 | 0.174 |  | 1.02 | 1.01 - 1.04 |  |  |  |

\*Between models with and without seasonal harmonic regression terms \*\* Gay, bisexual and other men who have sex with men

After adjusting for volume of weekly testing, the amplitude of change was attenuated in heterosexual men and women. Seasonal variation in GBMSM remained statistically significant (ΔAIC 33; LRT: p <0.001]), but with a modest effect size (RR 1.04; (1.03–1.05)). Although statistically significant, the remaining seasonal effect among GBMSM was modest, corresponding to approximately a 4% increase between the annual mean and seasonal peak.

The seasonal effect in GBMSM persisted across sensitivity analyses. The timing and magnitude of change was not substantially altered by exclusion of COVID-19 weeks or adjustment for holiday periods. This indicates the presence of a weak yet significant seasonal trend that is independent of regular bank holiday service reduction, although inclusion of bank holiday weeks improved model fit in GBMSM (ΔAIC: 3.76, LRT p = 0.021) (see supplementary table S8).

## Discussion

### Principal findings

Using multiple complementary time-series methods for 14 years of national surveillance data, we found evidence for weak annual seasonality in gonorrhoea diagnoses in England. Seasonal variation was obscured by a secular trend, the impact of COVID-19 and the effect of service reductions during regular holidays on service availability. Apparent seasonal variation observed descriptively was substantially attenuated after accounting for testing activity and service disruption, leaving only a modest seasonal signal among GBMSM.

### Wider Context

Seasonality in gonorrhoea has been demonstrated previously in a range of settings [13, 15, 18–22, 32], however the seasonality observed in our analysis was less pronounced than patterns described in several previous studies. There are a range of possible reasons for differences between the results we present and existing literature, including differences in healthcare systems (both delivery and uptake), access to testing, and geographical differences in sexual behaviour.

There are also limited analyses that present results stratified by sexual orientation or behaviour. There are two examples that also observed seasonal variation in gonorrhoea diagnoses among GBMSM in Australia. Both examples observed a peak in gonorrhoea diagnoses in summer, one also finding that this coincided with a higher number of partners compared to winter[22].

The majority of these analyses were also published before the onset of the COVID-19 pandemic, which caused short-term disruptions to sexual behaviour and longer-term changes in SHS delivery[1, 10, 11, 33] including the expansion of online self-sampling for STIs[34, 35] (and the increases in asymptomatic testing that this has facilitated [36, 37]).

### Surveillance implications

The surveillance data we present reflects variations in mode, volume of and reason for healthcare utilisation as well as infection dynamics. This introduces an inherent complexity and cautions against immediately interpreting patterns in diagnoses as patterns in transmission or sexual behaviour. We cannot fully rule out testing being connected to incidence, as people may seek tests when they have perceived a genuine need [31, 33, 38]. For example, we observed that testing for gonorrhoea increased in autumn (see figure 2), which could feasibly indicate potential patterns of higher partner changes over the summer and may also reflect symptoms due to an STI that prompted testing. While adjustment for underlying testing volume may improve the ease of interpretation, this does not perfectly isolate transmission. This becomes increasingly complex after considering changes such as the introduction of HIV-PrEP[39], the scaling up of online self-sampling for STIs [36], asymptomatic HIV/STI screening among GBMSM[40], and overall SHS uptake changes[1, 8]. Unfortunately, we do not have sufficient GUMCAD data for the study period regarding reasons for healthcare seeking, such as whether a patient reported symptoms at attendance or the number of sexual partners.

One example of the impact of service availability is the regular closures during public holidays and the impact of COVID-19, which caused observable reductions in testing and diagnoses[1, 33]. These are periods which have had expected reduction in service capacity[24] which will limit the number of diagnoses and tests possible and may not always represent a drop in gonorrhoea transmission. It is important to acknowledge the availability of SHSs, as these predictable healthcare-system disruptions can create an apparently recurring epidemiological signal[41, 42]. This is important for interpreting the epidemiology of both STIs and infectious diseases generally.

We presented the findings from a range of methodologies, these include descriptive analyses, wavelets, ACF and harmonic regression. The wavelet found no evidence for seasonality, ACF analyses observed a weak annual signal and harmonic regression analyses produced significant results. These methodologies allow us to ask different questions about the apparent seasonal variation observed within mean counts of tests and diagnoses. Harmonic regression asks whether a prespecified average annual sinusoidal component improves model fit [30], ACF asks whether observations separated by 52 weeks are correlated [43] and wavelets ask whether periodicity is present and persistent through time [28]. A statistically detectable annual harmonic term can coexist with weak evidence for periodicity, and this tension promotes caution when interpreting results. This suggests that tests and diagnoses exhibit recurring within-year variation, but provide limited evidence that this represents a strong, stable annual pattern that is consistent across the study period.

### STI implications

We observed a strong positive correlation between the number of weekly tests and diagnoses in GBMSM. This could be due to factors such as recommendations for frequent asymptomatic STI testing in GBMSM[40] (GBMSM reporting behaviours associated with higher STI transmission risk are recommended to test quarterly in England[40]). However, this may also indicate a relatively stable underlying prevalence among GBMSM. GBMSM have been shown to test more frequently, particularly GBMSM that live in London, report markers of risk, or use HIV-PrEP[31, 38]. In one community sample, 48% of GBMSM reported that their most recent in person SHS attendance was for HIV-PrEP access, which requires an STI test [33, 39].

GBMSM were the only group to have seasonality that persisted after adjustment for testing volume, which provides the strongest evidence for regular annual fluctuations that are not explained by testing alone. There are several potential mechanisms that drive annual fluctuations such as an increase in sexual mixing that has been reported previously[15], this could be related to seasonal changes in travel, and large events such as festivals during the summer[17, 22]. We also found that within-year fluctuations were not concentrated within our specified age groups or geographical regions. This suggests that consistent fluctuations in testing are not due to age or region-specific events such as fresher’s week (the first week of the academic year of university in the UK). This has potential implications for strategic planning within SHSs for both local events and a general post-summer increase in testing.

Among women and heterosexual men, we observed a peak in diagnoses that occur in the same week; however, this was not present after adjusting for testing volume. Following COVID-19, in person correlation between diagnoses and testing was particularly weak in these groups, while online correlations remained stronger. This may reflect changes not only in testing modality, but also in the populations accessing these different test modalities and SHS more generally[44]. Following the COVID-19 pandemic and the scale-up of online testing, in person services are increasingly prioritised for those requiring in person clinical assessment, including people with symptoms[45]. This suggests that the populations of people attending SHS for in person care before and after COVID-19 are not comparable. This means that surveillance patterns in women and heterosexual men may be more sensitive to changes in how and where people test.

The number of gonorrhoea diagnoses is also lower in women and heterosexual men compared to GBMSM, this complicates interpretation of results stratified by test setting or demographics. Differences in sexual behaviour, risk, healthcare-seeking and reasons for testing within these populations could obscure seasonal patterns occurring within particular subgroups.

### Strengths and Limitations

This study uses national surveillance data with 14 years and >23 million tests, where we use multiple complementary methods to explore seasonality in both tests for and diagnoses of gonorrhoea. GUMCAD also allows us to stratify by demographic variables (such as gender, sexual orientation, age group, region of residence and ethnicity), as well as test setting (online vs in person). This allowed us to produce a comprehensive exploration of seasonal fluctuations in gonorrhoea diagnoses in England.

However, there were also a series of limitations that reduce the interpretability and generalisability of our findings. As diagnoses depend on testing and service access; this is not a measure of incidence. This study also utilised an ecological design, this use of aggregate data prevented adjustment for individual-level factors.

Due to lower numbers of diagnoses in some demographic groups, we had difficulty interpreting results from smaller strata, this includes some age and ethnic groups. This reduced our ability to make statements about some smaller demographic groups that may have a disproportionate burden of STIs[1, 2]. While our results surrounding patterns in testing for gonorrhoea may be generalisable to other STIs, we are unsure how generalisable seasonality of gonorrhoea diagnoses would be to the diagnoses of other STIs, due to differences in epidemiology between these pathogens [1, 2].

### Conclusions

Overall, we observed a small seasonal variation in gonorrhoea diagnoses, however this only appeared to be independent of testing volume in GBMSM. Within STIs, the potential for seasonal variation should be considered within SHS strategy and for the introduction, monitoring and evaluation of novel interventions for the prevention of STIs. These results also highlight the potential complexity involved when attributing analyses of diagnoses counts to underlying transmission. Analyses of surveillance datasets should, where possible, consider the wider context of testing activity, service availability and structural disruptions to provisions of care.

## Abbreviations

ACF: autocorrelation function
AIC: Akaike’s Information Criterion
GBMSM: Gay, bisexual and other men who have sex with men
HIV-PrEP: HIV pre-exposure prophylaxis
LRT: likelihood ratio test
RR: risk ratio
SHS: Sexual health service
STI: Sexually transmitted infection

## Acknowledgement

We would like to offer our thanks to all the sexual health services that report GUMCAD data to UKHSA.

## Data availability statement

All data were collected within statutory approvals granted to the UK Health Security Agency for infectious disease surveillance and control. The UK Health Security Agency has approval to handle data obtained by the GUMCAD STI surveillance system under Regulation 3 of the Health Service (Control of Patient Information) Regulations 2002. Requests for aggregate data can be made by contacting the GUMCAD, where all publicly released data must adhere to UKHSA data sharing guidelines.

## Author contributions

GB, RO, HM, EF developed an analysis plan with support from JG. RO completed the dataset curation. GB carried out the analysis and write-up of the first manuscript draft. All authors contributed to successive drafts and reviewed and approved the final manuscript.

