## Supplementary material for "Seasonal variation in gonorrhoea diagnoses: an ecological study of testing and diagnoses using national surveillance data in England, 2012-2025": Fig S

Fig S1 Mean weekly gonorrhoea tests, diagnoses and positivity by gender and sexual orientation, England, 2012–2025.

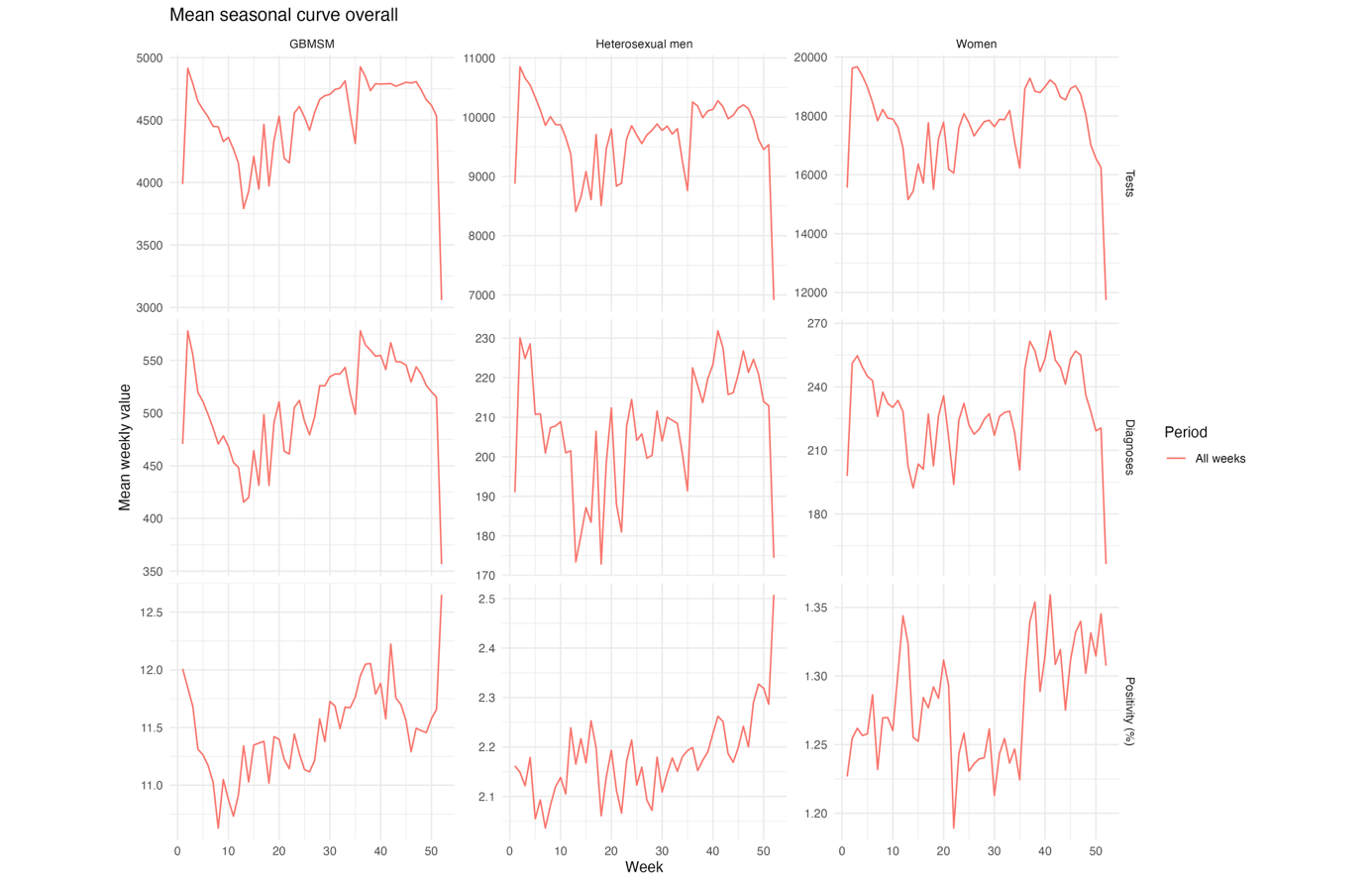

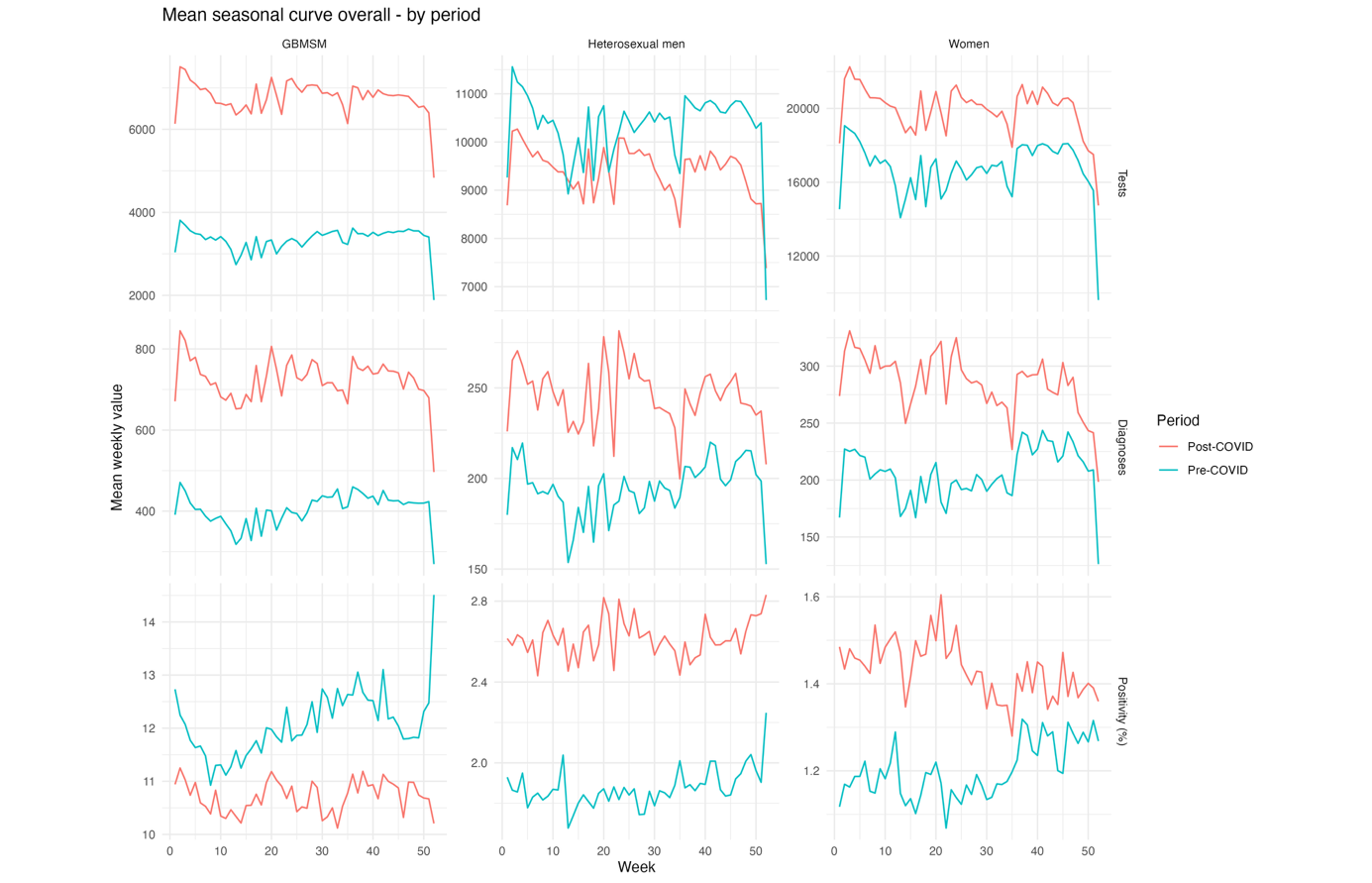

GBMSM: gay, bisexual and other men who have sex with men.

Fig S2. Mean weekly gonorrhoea tests, diagnoses and positivity by age, gender and sexual orientation, England, 2012–2025.

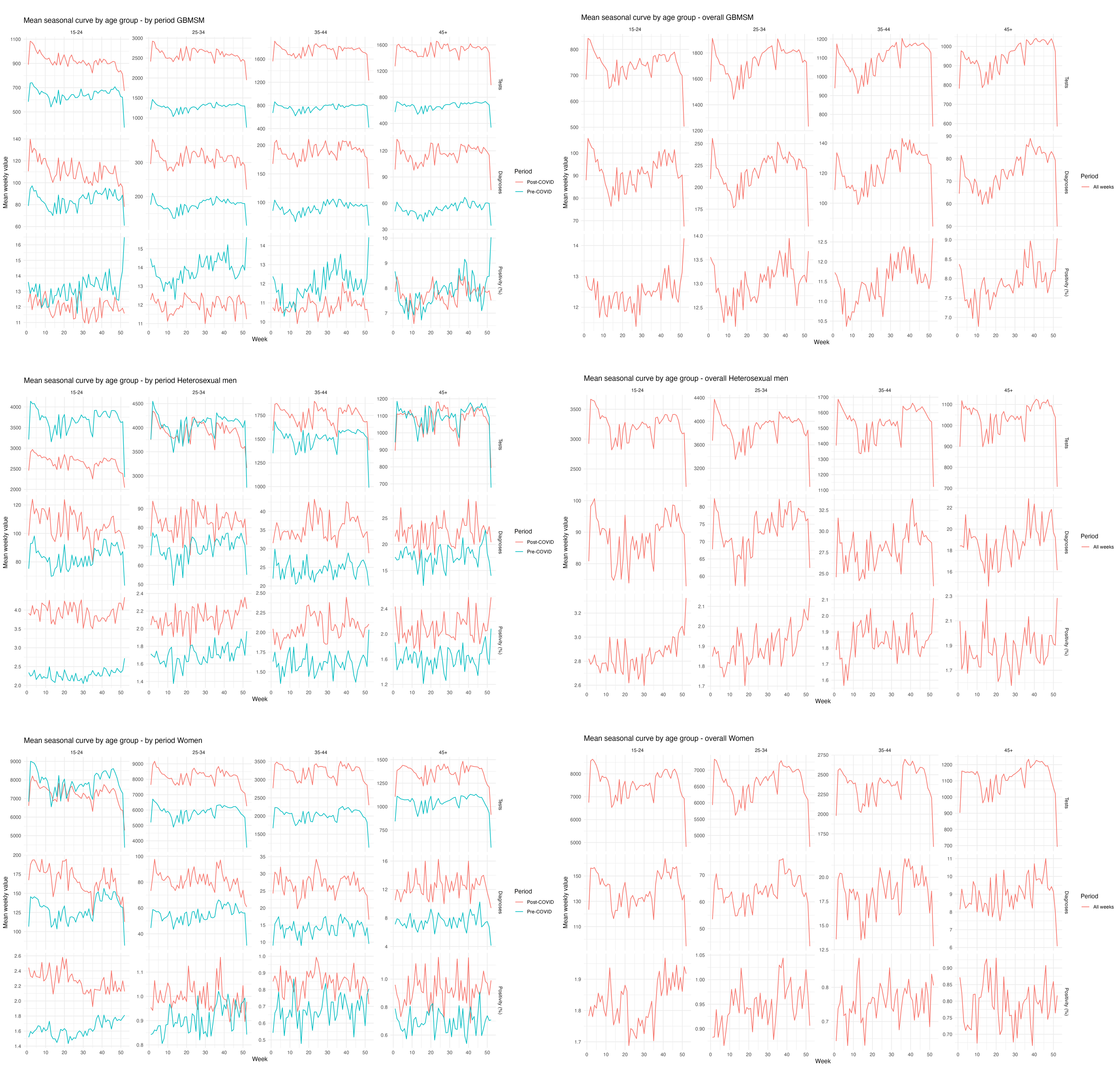

GBMSM: gay, bisexual and other men who have sex with men.

Fig S4 Mean weekly gonorrhoea tests, diagnoses and positivity by ethnicity, gender and sexual orientation, England, 2012–2025.

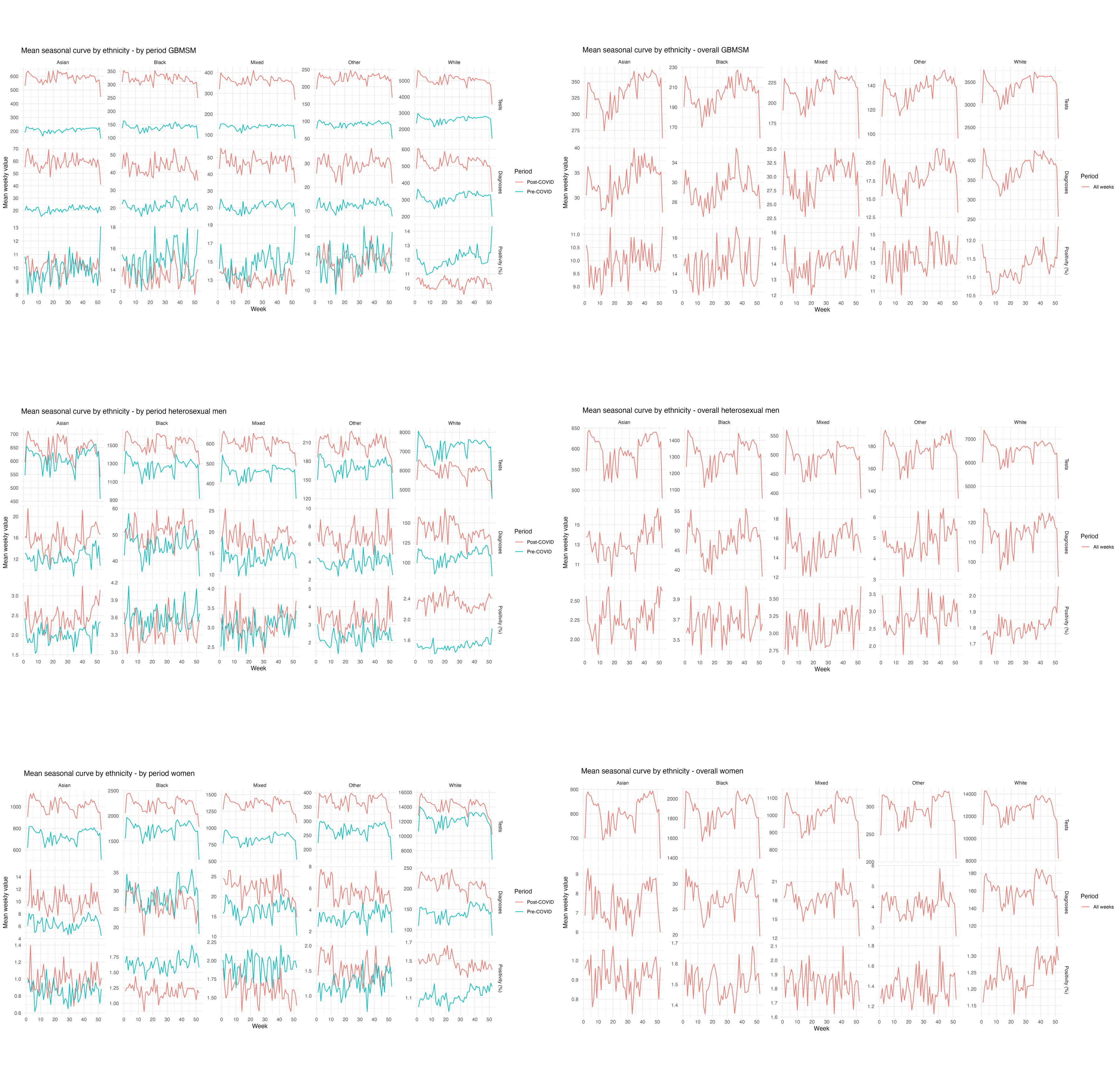

GBMSM: gay, bisexual and other men who have sex with men.

Fig S5 Mean weekly gonorrhoea tests, diagnoses and positivity by test setting, gender and sexual orientation, England, 2012–2025.

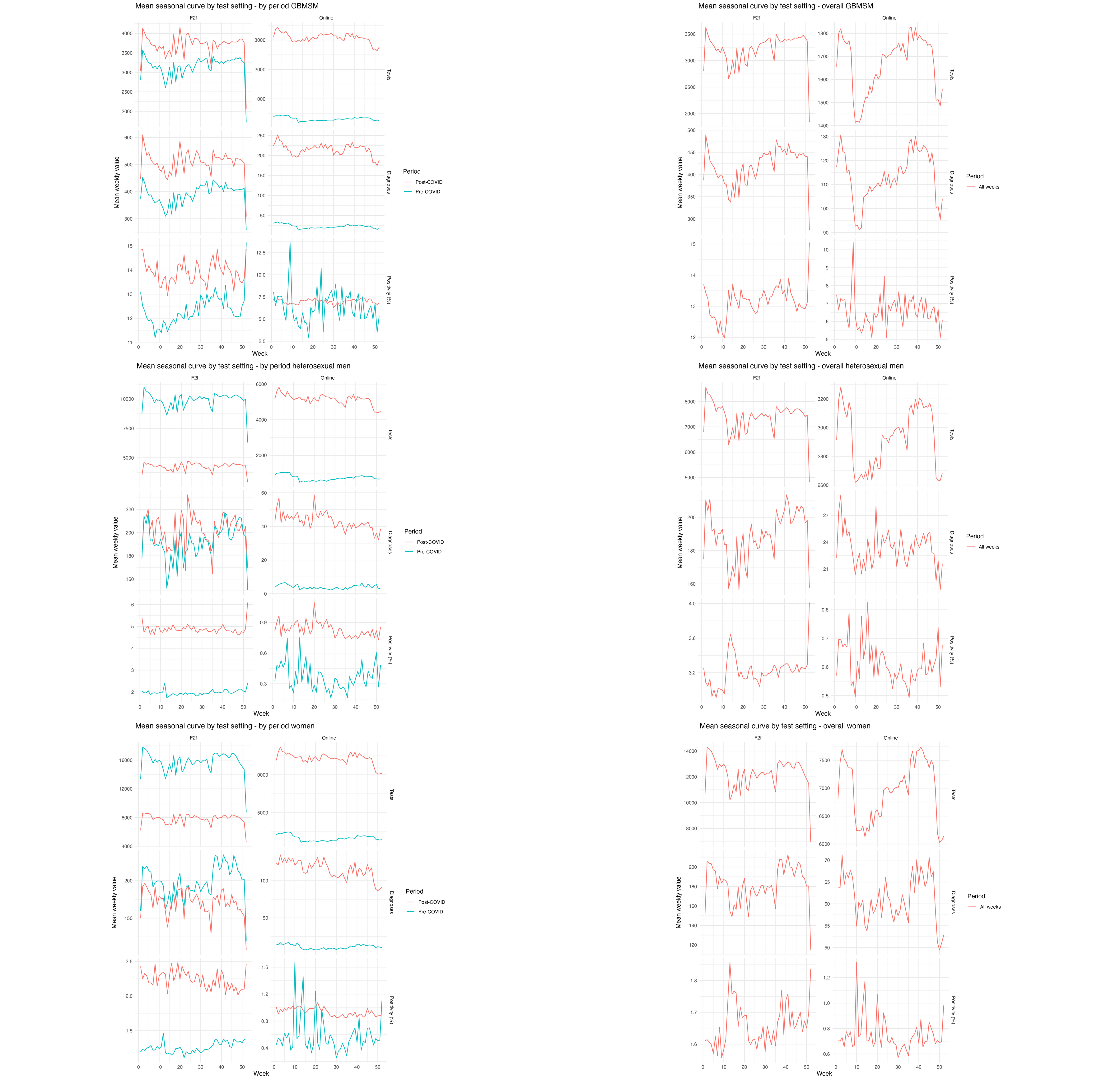

GBMSM: gay, bisexual and other men who have sex with men.

Fig S6. Mean weekly gonorrhoea tests, diagnoses and positivity by public health region, gender and sexual orientation, England, 2012–2025.

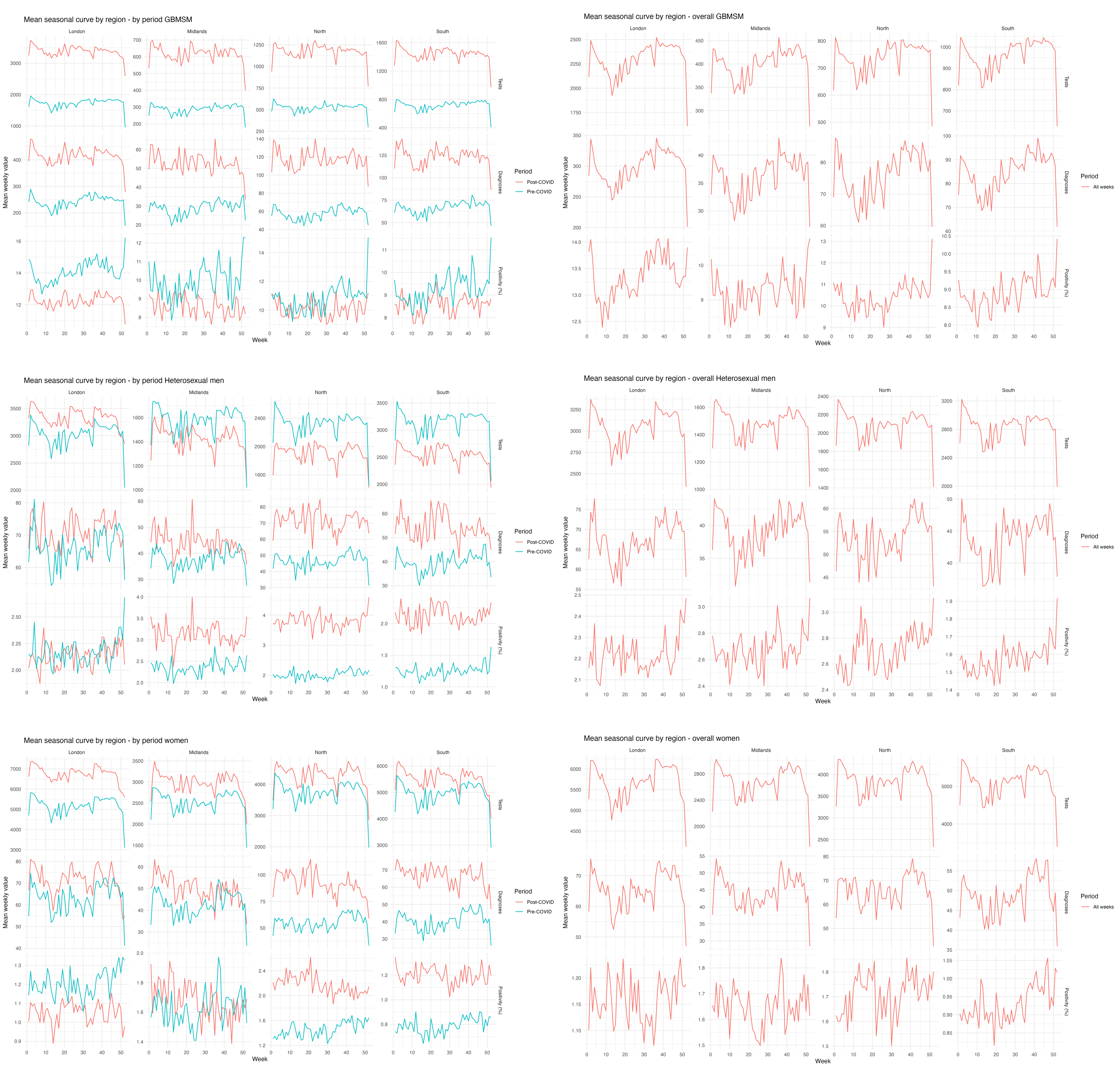

GBMSM: gay, bisexual and other men who have sex with men.

Fig S6. Autocorrelation of weekly gonorrhoea tests and diagnoses by gender and sexual orientation, England, 2012–2025.

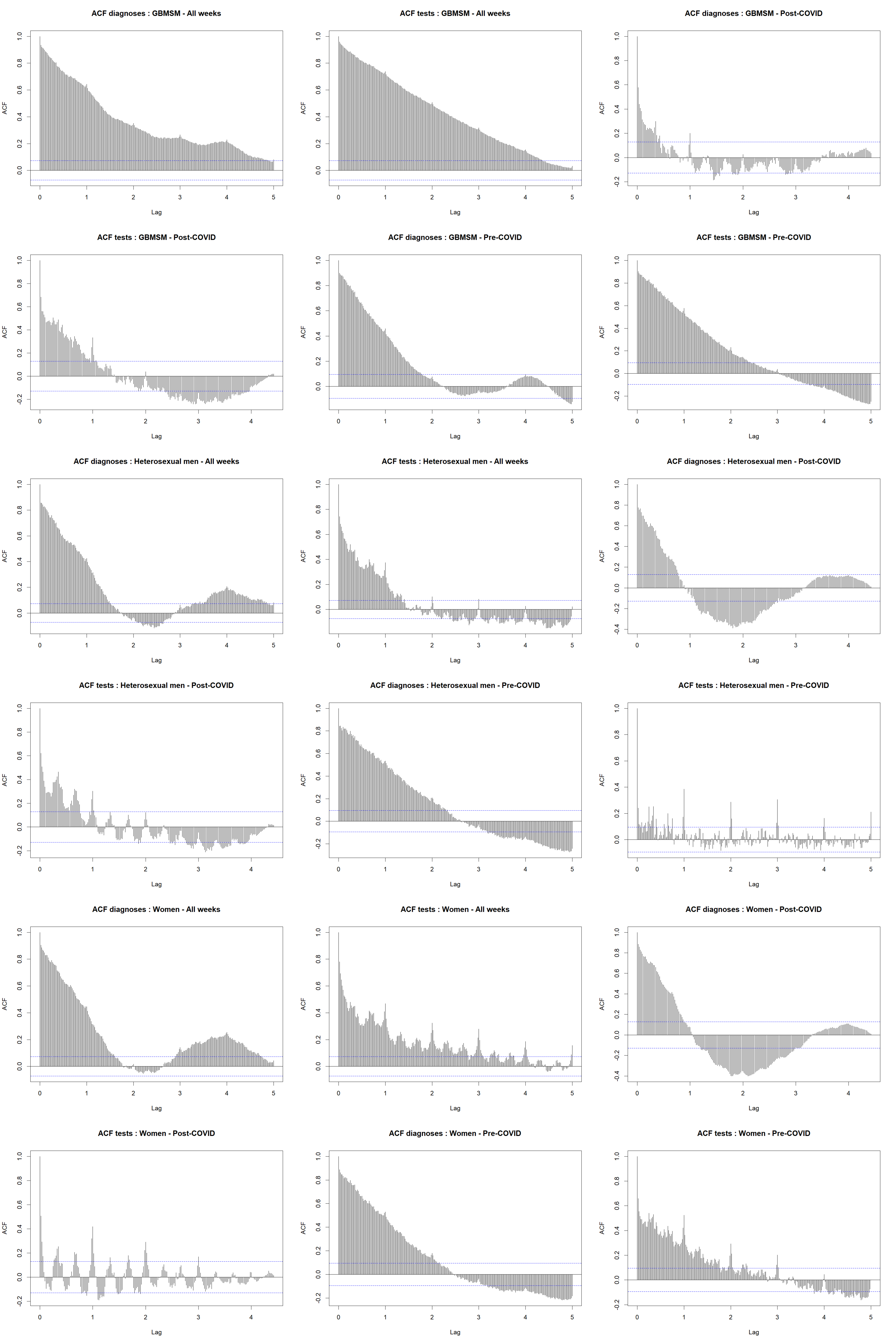

GBMSM: gay, bisexual and other men who have sex with men.

Fig S8 Wavelet power spectra of weekly gonorrhoea tests and diagnoses by gender and sexual orientation, England, 2012–2025.

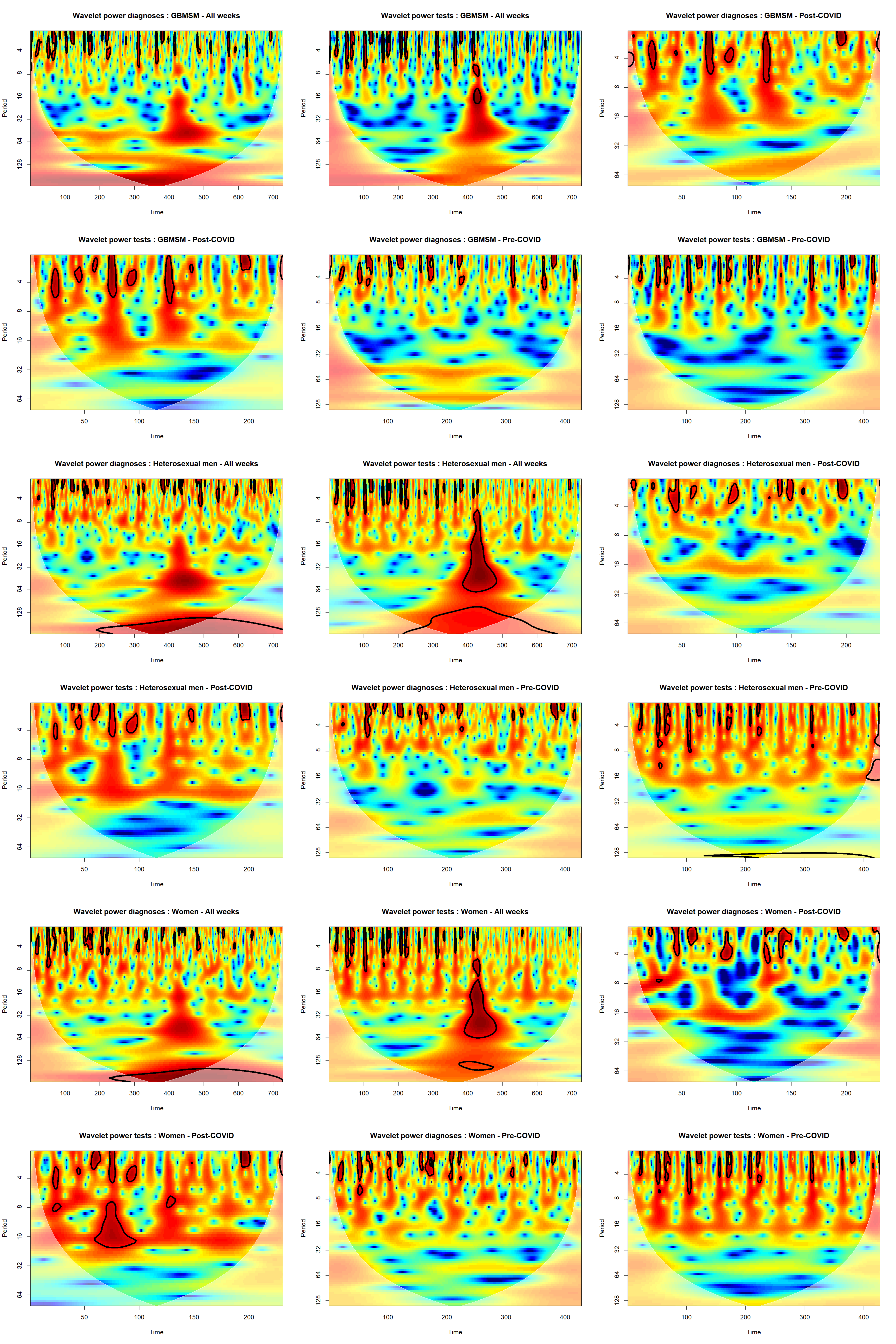

GBMSM: gay, bisexual and other men who have sex with men.
